# Individual Heterogeneity in Mood–Behavior Associations Revealed by Wearable and Smartphone Digital Phenotyping

**DOI:** 10.64898/2026.11.27.26369013

**Authors:** Miaoyang Kong, Kai He, Yu Fang, Elena Frank, Chunyu Li, Amy Bohnert, Srijan Sen, Meng Wang

## Abstract

The advent of wearable devices and smartphones has enabled continuous, objective assessment of health behaviors and has helped to elucidate the relationship between these behaviors and mental health at a population level. However, with limitations in sample size and longitudinal follow-up, studies to date have not elucidated the presence and nature of heterogeneity in sensitivity of these digitally-assessed health behaviors between individuals. Here, we characterize individual-specific associations between daily mood and 42 wearable- and phone-derived features spanning 9 behavioral and physiological categories, such as sleep, phone use and geolocation, across 12 months, in a population experiencing substantial behavioral stress. We found substantial interindividual heterogeneity, with the same feature exhibiting positive, negative, or nonsignificant associations with mood across participants. For example, among the 1,096 participants with sufficient step counts and mood data, 22.2% had a positive association between the two, while 2.0% had a negative association and 75.8% had no significant association. Significant associations in opposite directions at different time points were uncommon, suggesting temporal consistency in association direction within individuals. Although correlations among mood–feature associations across behavioral categories were generally weak, moderate correlations emerged between some features from different categories. Together, these findings suggest that behaviors track with daily mood differently across individuals and identify candidate targets for testing personalized guidance.

## Introduction

Health behaviors have long been linked to mental health and well-being, but retrospective reports and infrequent assessments make it difficult to capture how these behaviors vary from day to day. Smartphones and wearables allow repeated, passive measurement in daily life^1,2^. For example, in the multicenter RADAR-MDD study, less regular sleep timing measured by Fitbit was associated with more severe depressive symptoms^3^. In the UK Biobank, greater accelerometer-measured physical activity was associated with a lower risk of developing depression^4^. Apple’s SensorKit framework broadens what can be measured beyond sleep and physical activity^5^. Location visits^6,7^, call and messaging activity^8^, keyboard use^9^, and ambient light^10^ provide complementary information on where people spend time, how they use their phones, and the environments in which their daily routines unfold. Yet associations averaged across participants do not tell us whether the same behaviors track with mood for different people. If these associations differ meaningfully across individuals and are consistent within individuals over time, they could help identify which behaviors to prioritize when testing personalized guidance.

The transition into medical internship provides a prospective model for addressing this question: the onset of multiple stressors is predictable, and behavior and mood can be measured before and after it^11^. In 1,279 Intern Health Study participants, we paired daily mood ratings with 42 wearable- and phone-derived measures. We examined which measures tracked with daily mood within individuals, how the strength and direction of these associations varied across people, whether their direction was consistent before and during internship, and how the associations related to one another within and across domains.

## Results

### Digital features summary

1,279 interns (57.9% female; age 27.9 ± 2.8 years) provided sufficient baseline and internship mood and mobile technology data for inclusion in analyses (see Supplementary Fig. 1 for details of participant inclusion). On average, subjects provided mood ratings on 33 (±19) days before internship started (baseline) and 132 (±92) days during the internship year (Table 1). In parallel, subjects provided mobile technology data on 60 (±24) days before internship and 338 (±73) days during the internship year.

**Table 1.** Cohort demographics (*N* = 1,279).

|  |  |  |  |
|---|---|---|---|
| Age (years), mean (SD) | 27.85 (2.76) | Specialty, *N* (%) |  |
| Sex (female), *N* (%) | 740 (57.86) | Internal medicine | 334 (26.11) |
| Baseline PHQ-9, mean (SD) | 3.14 (3.18) | Surgery | 156 (12.20) |
| Average internship PHQ-9, mean (SD) | 5.73 (3.77) | Ob/Gyn | 48 (3.75) |
| Internship days of mood data recorded, mean (SD) | 131.60 (91.87) | Pediatrics | 95 (7.43) |
| Internship days of wearable- or phone-derived data recorded, mean (SD) | 338.15 (73.38) | Emergency medicine | 124 (9.70) |
| Race/ethnicity, *N* (%) |  | Med/Peds | 30 (2.35) |
| White | 701 (54.81) | Family practice | 95 (7.43) |
| Black/African American | 72 (5.63) | Anesthesiology | 73 (5.71) |
| Hispanic/Latino | 50 (3.91) | Neurology | 41 (3.21) |
| Asian | 257 (20.09) | Psychiatry | 80 (6.25) |
| Arab/Middle Eastern | 31 (2.42) | Transitional | 41 (3.21) |
| Other/Multiracial/Not reported | 168 (13.14) | Other/Not reported | 162 (12.67) |

*N*, number of participants modeled in the full-year or sub-period analysis; *SD*, standard deviation. Percentages may not sum to 100 because of rounding.

From the mobile technology data, we extracted 42 digital features spanning nine behavioral and physiological categories: sleep (n = 7), sleep variability (n = 7), physical activity (n = 2), heart rate and heart rate variability (HRV; n = 2), location visits (n = 3), keyboard usage (n = 3), call and messaging activity (n = 7), ambient light (n = 8), and circadian misalignment (n = 3) (Table 2).

**Table 2.** Feature dictionary.

| **Data Type** | **Data Category** | **Feature** | **Full-year Analysis (n)** | **Sub-period Analysis (n)** | **Definition/Equation** | **Note** |
|---|---|---|---|---|---|---|
| **Wearable-derived Data** | **Sleep** | **Asleep duration** | 518 | 578 | Actual sleep time (min) within the main sleep record (longest if several). | All sleep features of the night set to missing if < 30 or > 1,440 min, or if time in bed > 1,440 min. Missing if > time in bed. |
|  |  | **Bedtime** | 518 | 578 | Start of the main sleep record (h, relative to midnight of the wake date; negative values indicate before midnight). | — |
|  |  | **Wake-up time** | 518 | 578 | End of the main sleep record (h, relative to midnight of the wake date). | — |
|  |  | **Deep sleep** | 486 | 540 | Total duration of the deep sleep stage (min). | Missing if > asleep duration, or if all stages = 0. |
|  |  | **Light sleep** | 486 | 540 | Total duration of the light sleep stage (min). | Apple Watch “core” sleep classified as “light”. Missing if > asleep duration, or if all stages = 0. |
|  |  | **REM sleep** | 479 | 533 | Total duration of the rapid eye movement sleep stage (min). | Missing if > asleep duration, or if all stages = 0. |
|  |  | **Sleep efficiency** | 517 | 577 | $\frac{\text{asleep duration}}{\text{total time spent in bed}} \times 100\%$ | Provided by Fitbit. Derived for Apple Watch and Garmin. |
|  | **Sleep Variability** | **Δ Asleep duration** | 464 | 503 | Δ Asleep duration<sub>t</sub> = \|Asleep duration<sub>t</sub> − Asleep duration<sub>t-1</sub>\| | Missing if no record on the previous day. |
|  |  | **Δ Bedtime** | 464 | 502 | Δ Bedtime<sub>t</sub> = \|Bedtime<sub>t</sub> − Bedtime<sub>t-1</sub>\| |  |
|  |  | **Δ Wake-up time** | 464 | 503 | Δ Wake-up time<sub>t</sub> = \|Wake-up time<sub>t</sub> − Wake-up time<sub>t-1</sub>\| |  |
|  |  | **Δ Deep sleep** | 428 | 468 | Δ Deep sleep<sub>t</sub> = \|Deep sleep<sub>t</sub> − Deep sleep<sub>t-1</sub>\| |  |
|  |  | **Δ Light sleep** | 428 | 468 | Δ Light sleep<sub>t</sub> = \|Light sleep<sub>t</sub> − Light sleep<sub>t-1</sub>\| |  |
|  |  | **Δ REM sleep** | 423 | 463 | Δ REM sleep<sub>t</sub> = \|REM sleep<sub>t</sub> − REM sleep<sub>t-1</sub>\| |  |
|  |  | **Social jet lag** | 518 | 578 | Absolute difference (h) between daily midsleep and the participant’s median weekday midsleep over the analysis period.<br>SJ*L<sub>t</sub>* = \|*midsleep<sub>t</sub>* − *median*(*midsleep<sub>weekday</sub>*)\|,<br>$midsleep_t = bedtime_t + \frac{asleep\ duration_t}{120}$ | — |
|  | **Physical Activity** | **Steps** | 1,096 | 1,228 | Total daily step count. | — |
|  |  | **Active minutes** | 1,054 | 1,172 | Fitbit: fat-burn + 2 × (cardio + peak) in heart rate zone minutes, or fairly active minutes + 2 × very active minutes of tracker if heart rate zone minutes unavailable.<br>Garmin: moderate intensity minutes + 2 × vigorous intensity minutes.<br>Apple Watch: Apple exercise time. | Set to missing if > 1,440 min/day. |
|  | **Heart Rate and HRV** | **Resting HR** | 980 | 1,067 | Daily resting heart rate (bpm). | — |
|  |  | **HRV** | 863 | 934 | Daily average heart rate variability (ms).<br>Fitbit: RMSSD during sleep (≥ 3 h);<br>Garmin: RMSSD over the whole day;<br>Apple Watch: SDNN over the whole day. | Set to missing if 0 ms. |
|  | **Circadian Misalignment** | **CRCO–sleep misalignment** | 432 | 451 | The misalignment between the circadian rhythm in the central oscillator (CRCO) and the observed sleep midpoint, \|CRCO phase – sleep midpoint\| (h). |  |
|  |  | **CRPO–sleep misalignment** | 497 | 530 | The misalignment between the circadian rhythm in the peripheral oscillator (CRPO) and the observed sleep midpoint, \|CRPO phase − sleep midpoint\| (h). | See detailed definitions and formulas in Lee et al. (2024)<sup>1</sup>. |
|  |  | **Internal misalignment** | 440 | 458 | The internal misalignment between CRCO and CRPO, \|CRCO phase − CRPO phase\|. |  |
|  | **Ambient Light (Apple Watch-detected)** | **LUX median** | 485 | 534 | Median daily ambient illuminance (lux). | — |
|  |  | **% outdoor** | 485 | 534 | Proportion of time above the outdoor-light threshold (≥ 1,000 lux). | — |
|  |  | **LUX morning** | 459 | 503 | Mean illuminance (lux), 5 AM–12 PM. | — |
|  |  | **LUX evening** | 471 | 515 | Mean illuminance (lux), 5 PM–midnight. | — |
| **Phone-derived Data** | **Ambient Light (iPhone-detected)** | **LUX median** | 709 | 793 | Median daily illuminance (lux). | — |
|  |  | **% outdoor** | 710 | 794 | Proportion of time above the outdoor-light threshold (≥ 1,000 lux). | — |
|  |  | **LUX morning** | 687 | 762 | Mean illuminance (lux), 5 AM–12 PM. | — |
|  |  | **LUX evening** | 703 | 780 | Mean illuminance (lux), 5 PM–midnight. | — |
|  | **Location Visits** | **#3<sup>rd</sup> location** | 509 | 577 | Number of distinct places visited, excluding home and work. | No baseline data available in the 2023 cohort. |
|  |  | **Prop. 3<sup>rd</sup> location** | 509 | 577 | Proportion of time at locations other than home and work. |  |
|  |  | **Prop. work location** | 509 | 568 | Proportion of time at work. |  |
|  | **Keyboard Usage** | **Typing speed** | 285 | 561 | Characters per second during active typing. | Data available only for July–August 2023 in the 2023 cohort. |
|  |  | **Typing duration** | 285 | 561 | Total daily active typing time (s). |  |
|  |  | **Delete rate** | 285 | 561 | The rate of deletions = Total Deletes / Total taps |  |
|  | **Call and Messaging** | **Calls in** | 643 | 710 | Number of incoming calls per day. | — |
|  |  | **Calls out** | 643 | 710 | Number of outgoing calls per day. | — |
|  |  | **Call duration** | 643 | 710 | Total duration of calls per day (min). | — |
|  |  | **Call contacts** | 643 | 710 | Number of distinct contacts involved in calls per day. | — |
|  |  | **Messages in** | 612 | 670 | Number of messages received per day. | — |
|  |  | **Messages out** | 612 | 670 | Number of messages sent per day. | — |
|  |  | **Message contacts** | 612 | 670 | Number of distinct message contacts per 30-minute session, averaged across all sessions in a day. | — |

Δ features were calculated as the absolute difference between the values on day t and day t − 1, where t is any study day and t − 1 is the preceding calendar day. Δ features were derived from the raw features after quality control and were set to missing if either day was missing.
<sup>1</sup> Lee, M. P. et al. The real-world association between digital markers of circadian disruption and mental health risks. *npj Digit. Med.* **7**, 355 (2024).

### Interindividual heterogeneity in mood–feature associations

For each participant, we estimated the association between daily mood and each digital feature, adjusting for previous mood, weekend status, and nonlinear temporal trends modeled using generalized additive models (GAMs) (Methods).

The estimated feature coefficients revealed substantial heterogeneity in mood–feature associations across individuals and features (Fig. 1a). For every feature, both positive and negative associations were observed among participants at a nominal significance threshold of *p* < 0.05. For example, among the 1,054 participants with sufficient active minutes and mood data, active minutes were positively associated with mood in 18.8% of participants and negatively associated with mood in 1.4%.

**Fig. 1.**
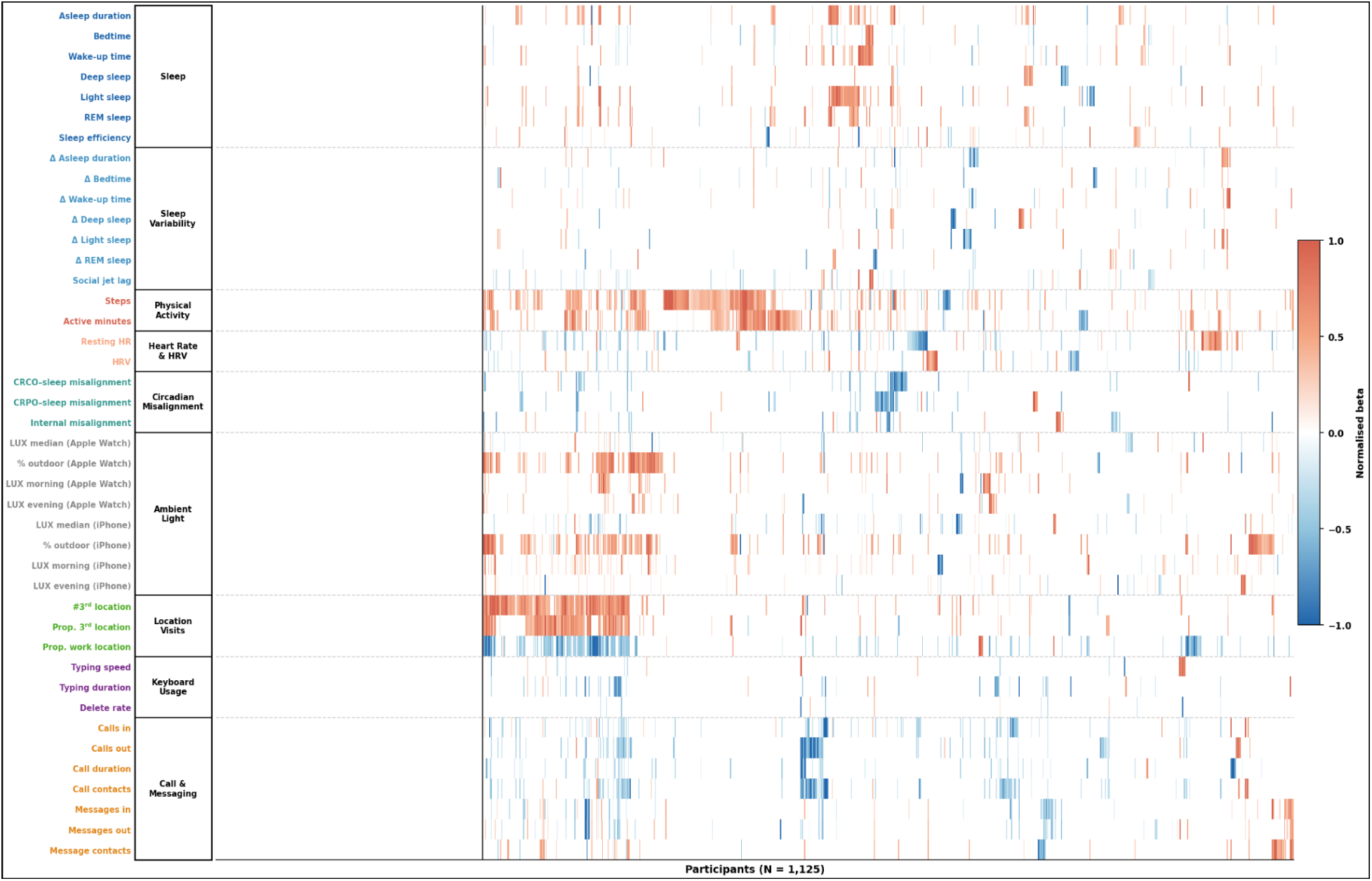
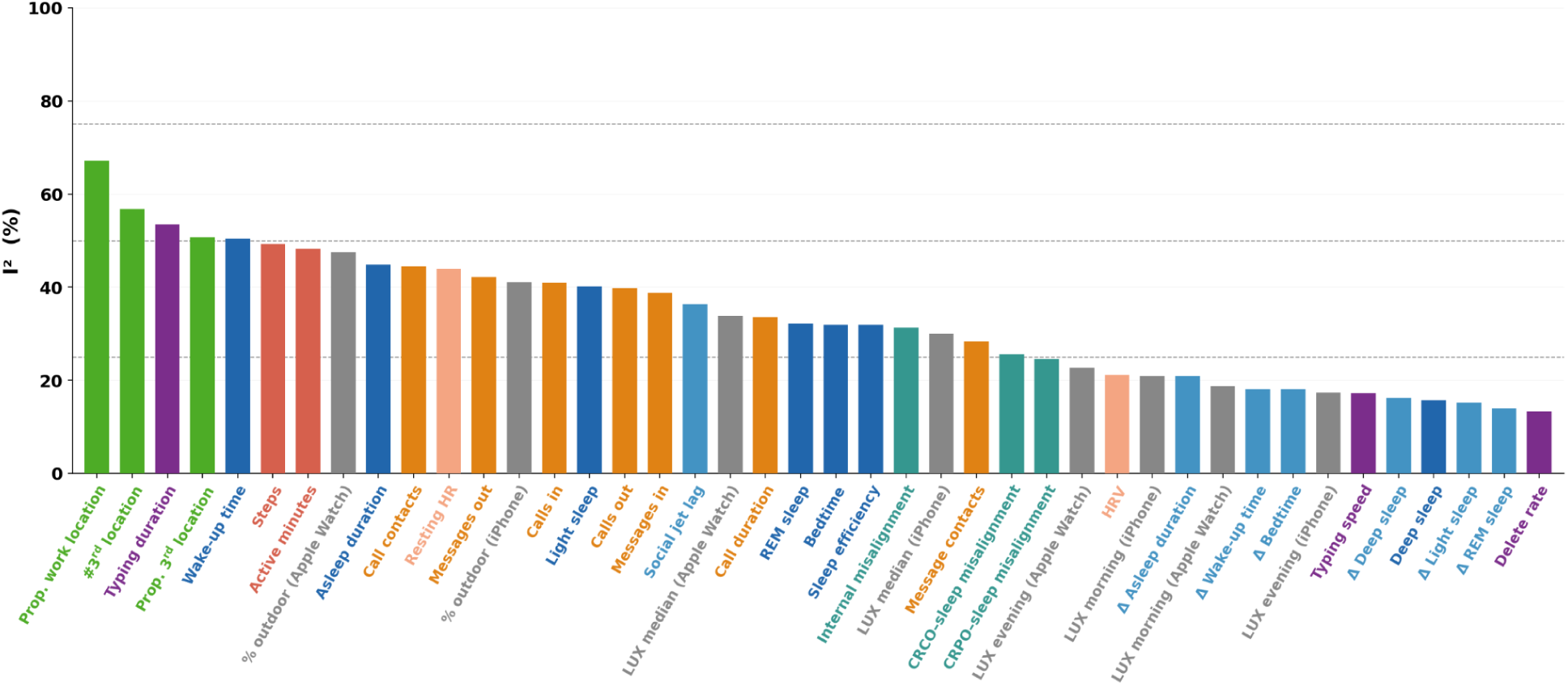
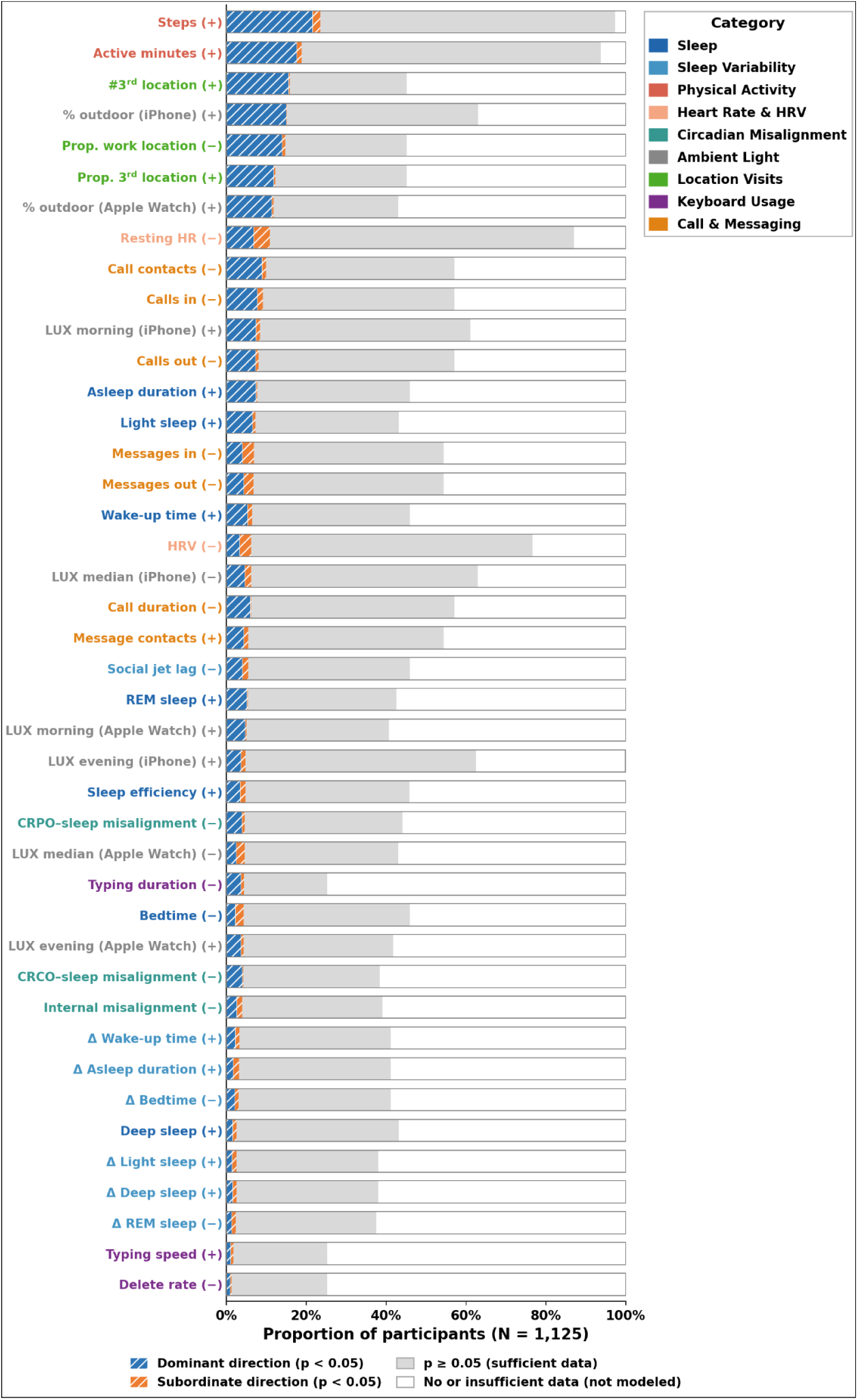
Heterogeneity of mood–feature associations across participants and wearable- and phone-derived features. (a) Heatmap of individual-level associations between mood scores and wearable- and phone-derived features across participants. A *p* < 0.05 threshold is used to include associations in the heatmap. The coefficients of participant–feature pairs not meeting this threshold, or pairs with missing or insufficient observations (see Methods), are set to zero and shown in white. Features are grouped by category along the y-axis, and each vertical line corresponds to an individual participant (N = 1,125). (b) Bar plot of between-participant heterogeneity in mood–feature associations. Bars show *I*² statistics, calculated from all participants modeled for each feature, representing the estimated percentage of variability in individual regression coefficients due to between-participant heterogeneity rather than sampling error (see Methods). Features are ordered by decreasing *I*²statistics, and colors indicate feature categories. Dashed lines mark reference *I*² values of 25%, 50%, and 75%. (c) Distribution of participants by the direction of mood–feature associations for each wearable- or phone-derived feature. For each feature, the more common direction of associations among participants meeting the *p* < 0.05 threshold was defined as the dominant direction, and the less common direction as the subordinate direction. Associations not meeting this threshold are shown separately for participants with sufficient data (*p* ≥ 0.05) in grey and for participants who were not modeled because of not reaching the minimum observation criteria in white (see Methods). The sign after each feature label indicates the dominant direction. Features are ordered by the proportion of participants whose associations meet the *p* < 0.05 threshold, regardless of direction, with ties ordered by the proportion of participants with sufficient data.

We quantified heterogeneity in association strength for each feature using the *I*^2^ statistic, which estimates the proportion of variation in individual coefficients due to true differences between individuals rather than sampling error (Fig. 1b; Methods). *I*^2^ values, calculated across participants with sufficient data regardless of significance, ranged from 13.3% to 67.1% across features, with a median of 32.1%. Proportion of time spent at work (67.1%), number of third locations visited (56.7%), typing duration (53.5%), proportion of time spent at other locations (50.7%), and wake-up time (50.4%) were the features that produced the highest heterogeneity.

Across all 1,125 participants, step count had the highest proportion of associations in the dominant direction, which is the more common direction among nominally significant associations (21.6%; Fig. 1c). However, when restricting the analysis to participants with sufficient data for model fitting, location-related features, particularly the number of third locations visited (34.4%) and the proportion of time spent at work (30.8%), showed the highest proportions of dominant-direction associations (Supplementary Fig. 2). Associations involving physical activity and location visits tended to favor one direction, whereas those involving bedtime and HRV were more evenly balanced between positive and negative associations. These findings highlight substantial feature-dependent differences in the direction of mood–behavior associations across individuals.

### Temporal consistency of individual-specific mood–feature associations

We next investigated the temporal consistency of individual-specific mood–feature associations across the baseline period and four quarters of the internship year. For each participant and period, we fitted GAMs to estimate feature–mood associations (Methods). The association of each period was classified as a positive coefficient passing the nominal significance threshold, a negative coefficient passing the nominal significance threshold, or a coefficient not passing the threshold. Next, to characterize individual-level temporal patterns, we further classified each participant’s trajectory for each feature into one of four categories: (i) Directionally consistent (+), at least one significantly positive association and no significantly negative associations; (ii) Directionally consistent (−), at least one significantly negative association and no significantly positive associations; (iii) Directionally inconsistent, significant associations in both positive and negative directions; and (iv) Always nonsignificant (NS).

Among all participant–feature pairs, 64.9% were Always NS, 33.0% were directionally consistent (18.5% positive and 14.5% negative), and 2.1% were directionally inconsistent. The distribution of these temporal patterns varied across features (Fig. 2). Directionally consistent classification was particularly prevalent among category of location visits: number of distinct locations visited except home and work (51.9% vs. 47.1% Always NS), the proportion of time spent at locations other than home and work (52.7% vs. 44.1% Always NS), and the proportion of time spent at work (54.1% vs. 43.2% Always NS). Directionally consistent associations were also common (42–48%) for physical activity (43.0–47.6%), typing duration (45.1%) and the proportion of time above the outdoor-light threshold (% outdoor; 42.1–45.7%), and ranged from 20.6% to 37.0% for the remaining features. Together, these findings suggest that, among participants exhibiting statistically significant feature–mood associations, reversals in the direction of significant associations across internship quarters were uncommon.

**Fig. 2.**
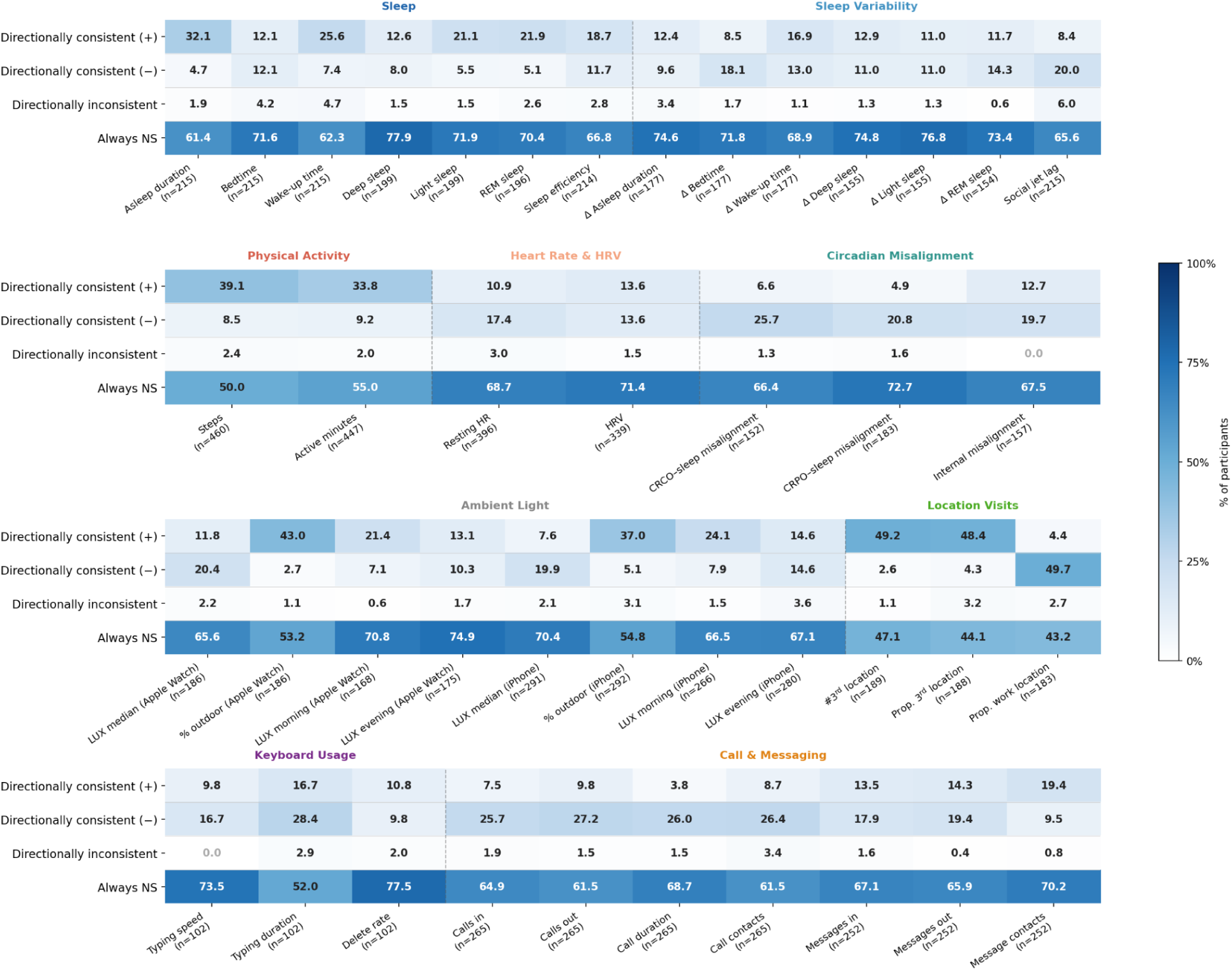
Temporal transition patterns of individual mood–feature associations across baseline and four quarters. Heatmap showing the proportions of participants with different temporal transition patterns in mood–feature associations across baseline and four quarters. Only participants with mood–feature associations available for at least four of the five periods were included. A *p* < 0.05 threshold was used. Participants were classified as Directionally consistent (+) / (−) if at least one period passed this threshold, with all passing periods in the same direction (positive / negative); Directionally inconsistent if associations passing this threshold included both positive and negative directions across periods; or Always NS if no period passed this threshold. Cell values indicate the percentage of participants in each pattern for each feature. Features are grouped by category, and the number of participants for each feature is shown below each feature label.

### Correlation structure of mood–feature associations within and across behavioral categories

We next investigated the correlation structure of individual-specific mood–feature associations within and across categories. Within each category, we first identified subsets of highly correlated features (Supplementary Fig. 3), which often represented closely related behavioral measures, indicating that their associations with mood captured overlapping information. Next, we grouped these highly correlated features within each category into sub-categories and summarized their individual-specific association coefficients using the first principal component (PC1) to reduce redundancy. We then calculated pairwise correlations among the resulting composite association scores and the coefficients of features retained individually (Methods).

Overall, correlations between sub-categories were generally weak (|*r*| = 0.00 − 0.67; median |*r*| = 0.06). However, a subset of features from different categories exhibited relatively stronger associations (Fig. 3). Specifically, comparatively strong correlations were observed among location visits, physical activity, and ambient light (|*r*| = 0.19 − 0.33) and between typing duration and both messaging and call activity (|*r*| = 0.33 − 0.42). Moderate correlations were also observed between location visits and call activity ( |*r*| = 0.16 − 0.19), and among the proportion of time at work, circadian misalignment, and sleep duration (|*r*| = 0.14 − 0.22). These findings suggest that, although most mood–feature associations were relatively independent across behavioral categories, certain associations with mood tended to co-occur across different categories, potentially reflecting shared behavioral or physiological processes.

**Fig. 3.**
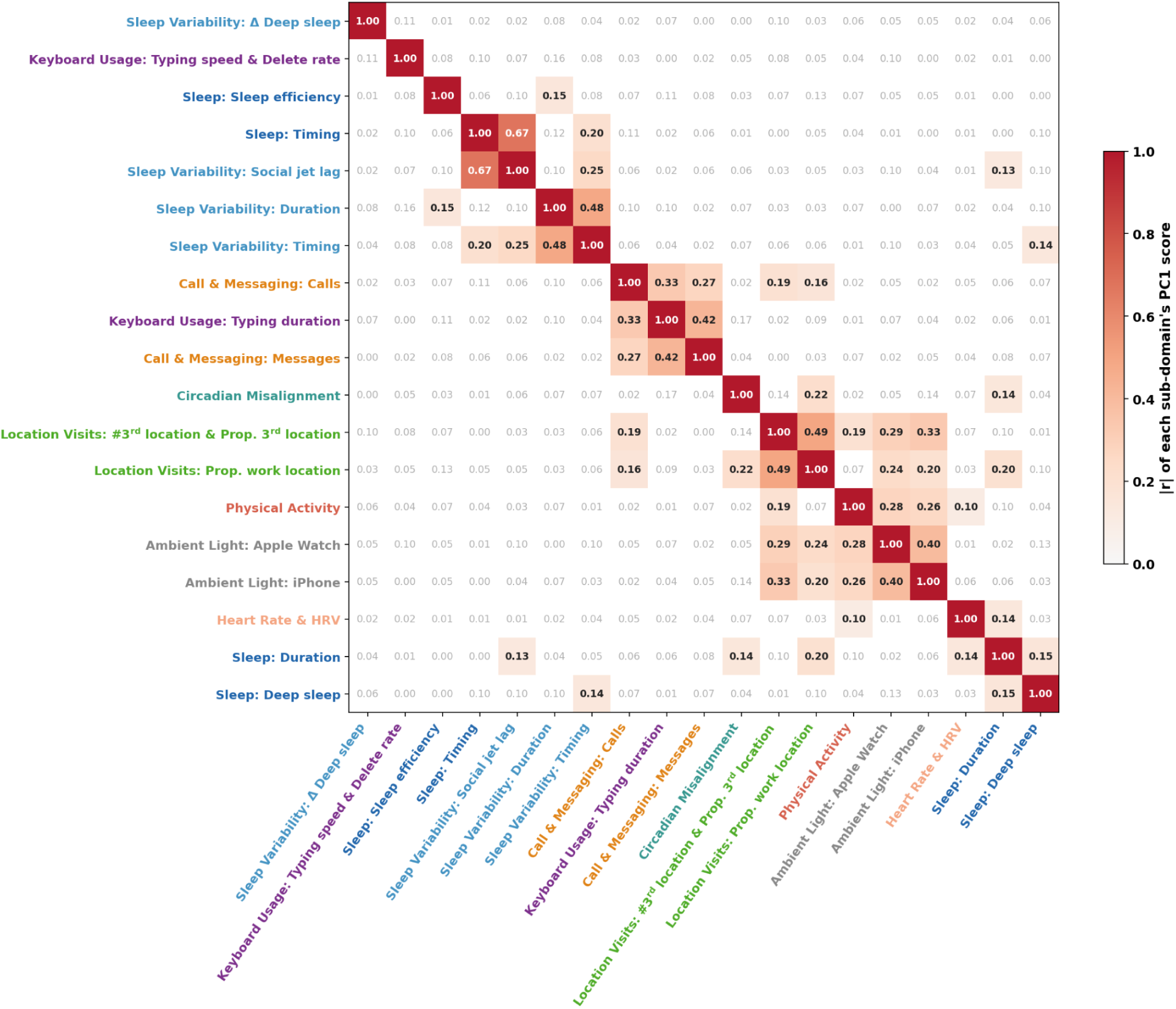
Correlation structure of individual mood–feature associations within and across behavioral categories. Heatmap of absolute Spearman correlations between first principal component (PC1) scores combined from regression coefficients across participants within each sub-category, or the coefficients of features retained individually (see Methods). Colored cells indicate correlations passing the false discovery rate threshold (*q* < 0.05). Sub-categories are ordered by hierarchical clustering based on |r| to show groups of sub-categories with similar association patterns.

## Discussion

In this study, we systematically characterized individual-specific associations between daily mood and a broad range of wearable- and phone-derived behavioral and physiological features in 1,279 medical interns over more than one year. Our findings revealed substantial interindividual heterogeneity in both the direction and strength of mood–feature associations. This finding suggests that whether and how strongly behavioral features associate with mood varies meaningfully between individuals and that the value of basing behavioral guidance to individuals based on population-average associations may be limited.

Further, associations meeting the nominal significance threshold rarely changed directions over time for an individual, suggesting that individual-specific relationships were relatively stable over time. While most mood–feature associations were weakly correlated across different behavioral categories, several groups exhibited stronger correlations, indicating that certain behavioral and physiological correlates of mood may be interconnected.

A key strength of this study is the comprehensive characterization of mood–behavior associations across a broad range of wearable- and phone-derived behavioral and physiological features. Previous digital phenotyping studies have often focused on individual behavioral categories, such as sleep^12^, physical activity^13^, or phone usage^14^, potentially overlooking the diverse and interconnected factors associated with daily mood fluctuations^10,15–17^. By integrating 42 digital features spanning 9 categories, including sleep, sleep variability, physical activity, heart rate and HRV, location visits, keyboard usage, call and messaging activity, ambient light exposure, and circadian misalignment, our study provides a more comprehensive assessment of individual-specific mood correlates in real-world settings. This multi-category approach enabled us not only to identify which features were most frequently associated with mood across individuals but also to characterize heterogeneity in their direction and strength and examine relationships among associations across categories. Notably, the relatively weak correlations observed between most behavioral categories suggest that this comprehensive approach is important.

With the comprehensive characterization of domains, a central finding of this study is that there is substantial interindividual heterogeneity in associations between daily mood and sensor-derived behavioral and physiological features. The field has identified associations between sensor-derived features and mental health across a series of behavioral domains^4,6,7,18,19^. Elucidating these population-level associations has been useful. However, our finding that the same feature can exhibit positive associations with mood in some individuals, negative associations in others, suggests that extrapolating from population-level associations to individual-level guidance may result in incorrect or imprecise guidance. Even for the features most commonly associated with mood, less than half of subjects had a statistically significant association. This further highlights the importance of a personalized approach^8,20^, as universal mental health prevention focused on the behaviors with the strongest or most consistent associations may still fail to help most people. Further, 24.7% of participants showed no statistically significant associations across any of the 42 examined features. It is not clear to what extent these individuals are not influenced by behavioral factors, and to what extent the behavioral domains relevant for these individuals were not assessed in this study.

Our findings provide a foundation for developing personalized feedback and behavioral intervention strategies that help individuals recognize their own mood–behavior patterns, identify potentially modifiable factors, and prioritize realistic behavioral goals. Importantly, because the observed associations are not necessarily causal, these recommendations should be considered hypotheses for future intervention studies rather than established strategies for improving mood. Prospective studies are needed to evaluate whether individualized feedback based on longitudinal digital phenotyping can promote behavioral changes and improve mental health outcomes.

Moreover, the observed temporal consistency of mood–feature associations suggests that individual-specific behavioral correlates of mood may remain relevant over time. Importantly, this finding raises the possibility that data collected over a sufficiently long observation period may help identify mood-related behavioral patterns that remain relevant over subsequent periods, potentially reducing the monitoring burden on individuals seeking personalized insights into their mood and behaviors.

There are several limitations of this study. First, missing sensor data reduced overall statistical power and affected the estimation of individual-specific mood–feature associations. Although we conducted sensitivity analyses to assess the robustness of the minimum data threshold required for the model fitting, potential bias due to non-random missingness cannot be excluded. Second, our association models adjusted for previous mood, weekend status, and nonlinear temporal trends; however, other potentially relevant but unmeasured factors, such as on-call shifts^21^ and acute stressors^11^, were not explicitly accounted for and may have influenced the observed associations. Third, we used a nominal significance threshold of *p* < 0.05 to classify mood–feature associations without adjusting for multiple comparisons. This approach was motivated by our primary objective of characterizing heterogeneity in association patterns rather than identifying novel statistically significant relationships. Nevertheless, the large number of tests may have increased the likelihood of false-positive associations and influenced our estimates of directional consistency and heterogeneity. Future applications involving personalized feedback or intervention recommendations should incorporate appropriate multiple-testing procedures and independent validation to improve the reliability of individual-specific associations. Fourth, daily mood was assessed using a single self-reported measure, typically completed in the evening, which may be subject to recall and reporting biases and cannot capture within-day mood fluctuations. Finally, our study focused on medical interns, a population exposed to substantial occupational stress^11^ and irregular work schedules^21^. The generalizability of our findings to other populations and settings remains to be established.

In conclusion, our study reveals substantial interindividual heterogeneity, temporal consistency in association direction, and correlation structures across behavioral categories in mood–behavior associations. By identifying individual-specific mood correlates across diverse wearable- and phone-derived features, our findings provide a foundation for personalized digital mental health monitoring and feedback strategies that help individuals better understand their behaviors, prioritize actionable changes, and ultimately improve mental health outcomes.

## Methods

### Cohort

The Intern Health Study (IHS)^11,12,16^ is a US national annual cohort study that follows physicians through their first year of residency training (intern year). Training physicians starting their internship in 2023 and 2024 were invited to participate in the study. Prior to the start of intern year, participants provided written consent and completed the baseline survey via the MyDataHelps study mobile application. The study was approved by the institutional review board at the University of Michigan.

### Data collection Daily mood

Before and throughout the intern year, subjects received a daily push notification asking, ‘On a scale of 1 (lowest) to 10 (highest), how was your mood today?’ This daily mood assessment was sent out at 20:00 every day by default, with participants able to set an alternative time between 17:00 and 22:00. Participants completed the daily mood assessment at a median time 20:27.

### Wearable-derived features

Daily and minute-by-minute measures of sleep, physical activity, and heart rate were collected from wrist-worn devices and retrieved through the device’s native API. Devices were either owned by participants or provided by the study, including Apple Watch (*N* = 894), Fitbit (*N* = 333), and Garmin (*N* = 103).

### Phone-derived features

Phone-derived data were accessed through Apple’s SensorKit framework. We collected keyboard usage^9^, call and message activity^14^, and location visits^10^ from participants’ iPhone. Ambient light^10^ was also collected through SensorKit from both the iPhone and the Apple Watch.

### Data processing

#### Harmonization across multi-devices

We harmonized comparable features across devices for these participants who wore multiple wrist-worn devices during the study period (283 with two devices, and 4 had three). A primary device was selected on a given day if it recorded resting heart rate, HRV, or sleep aside of step counts, and used for modeling. When more than one device type was considered as “primary device” throughout the study period, we chose the device with the most worn days linked with a mood record, over the whole study for the full-year analysis and within each period for the baseline and quarterly analysis.

Sleep efficiency, which is not reported directly in Apple Watch and Garmin, was computed following the definition used by Fitbit 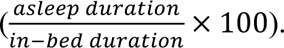

### Feature construction

Beyond the raw features collected by the wrist-worn devices and iPhone, we derived sleep variability features that have been associated with daily mood and depression independently of mean sleep levels^12^. We computed absolute day-to-day changes (*Δ s*_*t*_ = |*s*_*t*_ − *s*_*t*−1_|) for asleep duration, sleep-stage duration (deep, light, REM), and sleep timing (bedtime, wake-up time). Differences were defined only for observations on two consecutive calendar days and set to missing otherwise.

Second, to capture irregularity in sleep timing across the week, we computed a daily proxy inspired by Wittmann et al.^22^ ’s social jetlag (SJL) metric, defined as the absolute difference between mid-sleep times on free days (MSF) and workdays (MSW), SJL = |MSF − MSW|, where mid-sleep is defined as the midpoint between bedtime and wake-up time. For each day, the proxy was the absolute deviation of that day’s mid-sleep from the participant’s median weekday, SJL_proxy, *t*_ = >mid-sleep_*t*_ − *m̃*_weekday_>. The weekday median was computed over the full study period for full-year models and within baseline and each quarter for sub-period models.

In addition, we used minute-by-minute heart rate, step counts and sleep data to calculate circadian misalignment metrics following the protocol described in Lee et al.^18^ and Bowman et al.^23^.

### Individualized mood–feature association analysis

To quantify the association between feature and mood, we fitted a generalized additive model (GAM) between each feature and mood score for each participant. Mood–feature associations were estimated over the full study period and then separately for baseline (enrollment–June) and each of the four internship quarters: Q1 (July–September), Q2 (October–December), Q3 (January– March), and Q4 (April–June). For the full-year analysis, participants were included if they had at least 40 valid complete observations (mood, lagged mood, and the feature of interest), of which at least 10 were weekend days. In total, 1,125 participants met the criteria for inclusion in the full-year analysis. For the sub-period analysis, a period was included if it contained at least 15 valid paired observations, with at least 6 weekend days. 1,258 participants met the criteria for inclusion in at least one period. Overall, 1,279 participants in the analytic sample contributed to at least one section of the analyses.

The annual mood–feature association for participant *i* is modeled as follows:

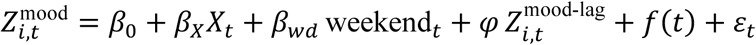

where *X*_*t*_ is the feature value on day t on its original scale, *weekend*_*t*_ is a binary indicator of whether day *t* is a weekend, 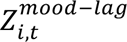 is the most recent mood score reported within the preceding three calendar days of day *t*, and *f*(*t*) is a smooth function of the day index *t* defined as the number of days since the participant’s first observation across the study period. Mood and lagged mood were standardized to z-scores using the annual mean and standard deviation of each participant. Thus *β*_*X*_ represents the change in standardized mood associated with a one-unit increase in the feature. The sub-period model shared the same specification, except that the standardization of the mood and lagged mood was computed within baseline and each quarter.

The smooth term *f*(*t*) was modeled as a cubic regression spline with basis dimension *k* = 10 (full-year) and *k* = 6 (sub-period). Smoothing penalties (*λ*) were estimated by Restricted Maximum Likelihood (REML)^24^, which adaptively determines the effective degrees of freedom (EDF) used by the spline. All GAMs were estimated using the mgcv package (version 1.9-4)^25^ in R (version 4.5.1). *β*_*X*_, its standard error, and its p-value were obtained from the parametric coefficient table returned by mgcv package.

### Heterogeneity metric of the feature coefficients

We used *I*² statistic to quantify the heterogeneity of the feature coefficients *β*_*X*_ across individuals. The *I*² statistic^26^ describes the percentage of the total variation in coefficient estimates that is due to true differences between individuals rather than to sampling error. For each feature, 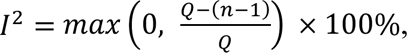 where *n* is the number of participants with a fitted model for that feature, and Q is Cochran’s Q statistic, calculated as 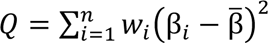 using inverse-variance weights 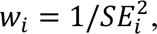 where *β_i_* and *SE*_*i*_ are the estimated coefficient and its standard error for participant*i*, respectively, and 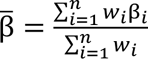 is the weighted mean coefficient. Values of *I*^2^ =25%, 50%, and 75% are conventionally interpreted as low, moderate, and high heterogeneity, respectively^27^.

### Feature coefficient combination

To investigate the correlation structure among feature coefficients, we conducted a three-step process. First, we addressed redundancy among features within the same category by identifying features that strongly correlated in their coefficients, such as asleep and sleep stages duration, or incoming and outgoing calls (Supplementary Fig. 3). Second, for each group of closely related features, we rank-transformed the coefficients of each feature across participants and applied principal component analysis (PCA). The first principal component (PC1), a weighted combination of the ranked coefficients, was used as a composite association score for the group.

This procedure yielded 13 composite features: sleep duration (asleep duration, light and REM sleep), sleep timing (bedtime and wake-up time), variability in sleep duration (day-to-day changes in asleep duration, light and REM sleep), variability in sleep timing (day-to-day changes in bedtime and wake-up time), physical activity (step counts and active minutes), heart rate (resting heart rate and HRV), third-location visits (number of distinct places except home and work and proportion of time spent at locations other than home and work), typing behavior (typing speed and delete rate), call activity (incoming and outgoing calls, call duration, and unique call contacts), messaging activity (incoming and outgoing messages, and unique message contacts), ambient light measured by iPhone (median, morning, and evening illuminance, and percentage of time outdoors), ambient light measured by the watch (the same four measures), and circadian misalignment (CRCO-sleep, CRPO-sleep, and internal misalignment) and six features were retained individually: deep sleep, sleep efficiency, day-to-day changes in deep sleep, social jet lag, typing duration and proportion of time spent at work, resulting in 19 sub-categories. Finally, Spearman correlation analyses were performed across these 19 sub-categories, and the false discovery rate (FDR) was controlled using the Benjamini–Hochberg procedure (*q* < 0.05).

### Sensitivity analysis of basis dimension (*k*) in GAM model

The adequacy of *k* was assessed by comparing the EDF and REML score of the time smooth across a range of basis dimensions (full-year: 4–25, sub-period: 3–12). For each analysis, we randomly sampled 200 participants, randomly selected a feature for each participant, and refitted the model at each *k* (Supplementary Fig. 4). Increasing *k* beyond the selected value (10 for full-year and 6 for sub-period) rarely increased EDF or improved the REML score, indicating that the selected *k* was sufficient for most fits.

### Sensitivity analysis of the observation inclusion criteria

To assess the robustness of our findings to a range of observation inclusion criteria, we refitted the models across a range of minimum observation (full-year: 20–110 days; sub-period: 7–60 days) and weekend-day (full-year: 2–25 days; sub-period: 2–15 days) thresholds (Supplementary Fig. 5). Under the thresholds that are less stringent than the selected thresholds (full-year: 40 minimum observations with at least 10 weekend days; sub-period: 15 minimum observations with at least 6 weekend days), the proportion of associations passing the *p*-value threshold, the number of participants, and the median standard error of coefficient *β*_*X*_ remained largely stable, whereas stricter thresholds progressively reduced the number of participants and the median standard error. The selected thresholds thus retained nearly all eligible participants while ensuring sufficient data for each model.

### Computation software

Data processing and visualization were performed in Python (version 3.10.9) with pandas (2.3.3), NumPy (1.23.5), SciPy (1.15.3), statsmodels (0.13.5), and Matplotlib (3.10.9). Modeling was fitted in R 4.5.1 using the mgcv package (1.9-4).

## Data availability

The de-identified data from Intern Health Study that support the findings described here are available from the corresponding author upon reasonable request.

## Code availability

The code for data processing and analysis is available upon reasonable request.

## Acknowledgements

We thank the medical interns who participated in the Intern Health Study. M.K., K.H., C.L., and M.W. were supported by M.W.’s startup fund from the Institute for Heart and Brain Health. We were all supported by NIH (R01MH101459, U01MH136025). This research was supported in part through computational resources and services provided by Advanced Research Computing at the University of Michigan, Ann Arbor.

## Author contributions

M.W. and S.S. conceived the study and supervised the research. M.K. and K. H. performed the data analysis. Y.F., A.B., S.S. and M.W. provided critical feedback on the analytical approach and results. M.K., K.H. and M.W. drafted the manuscript. Y.F., E.F., C.L., A.B., and S.S. contributed to the interpretation of the findings and revised the manuscript. All authors approved the final version of the manuscript.

