## Supplemental Data 1 for "Individual Heterogeneity in Mood–Behavior Associations Revealed by Wearable and Smartphone Digital Phenotyping"

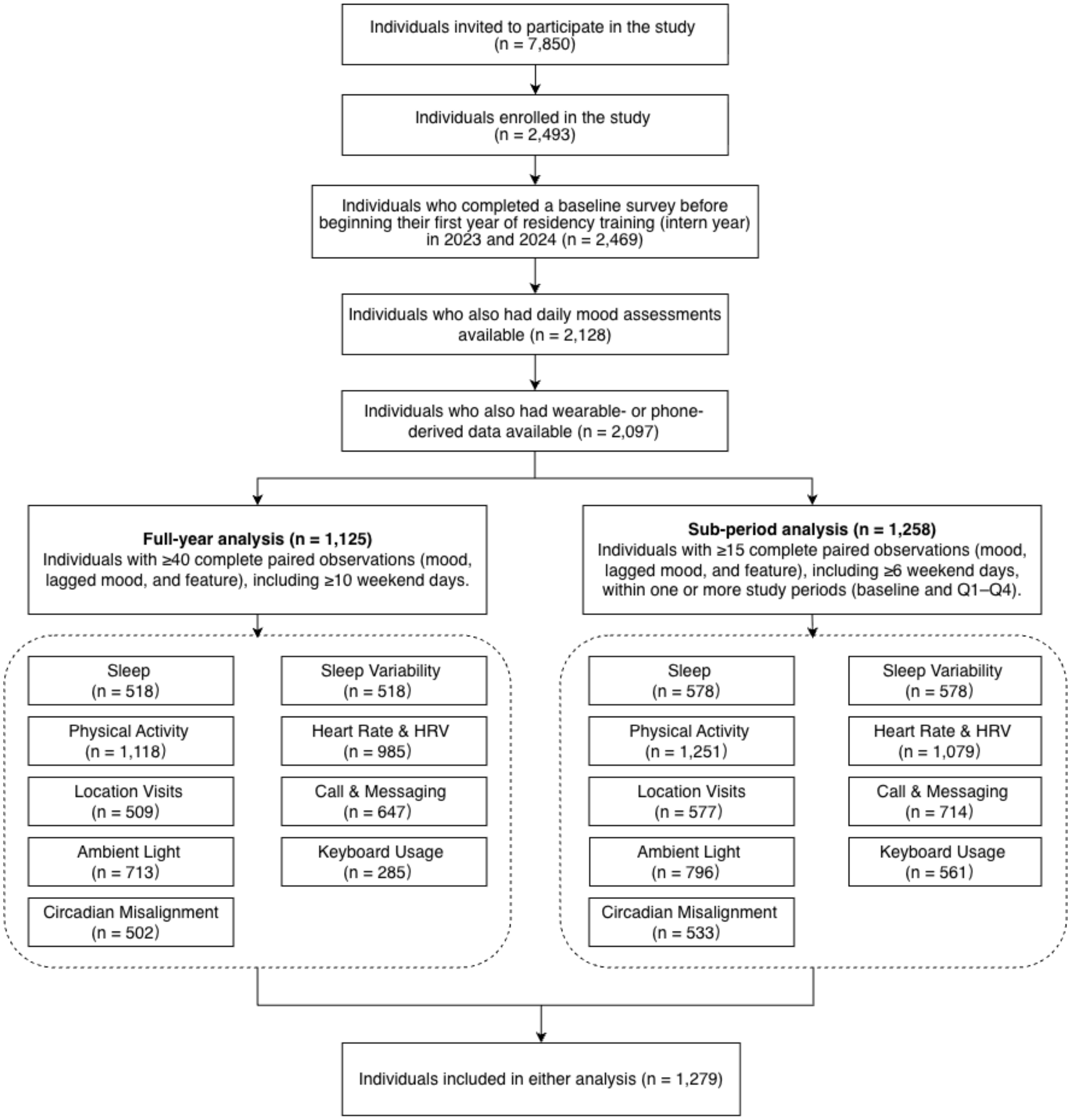



**Supplementary Fig. 1 Study Flow Diagram** | Flow diagram illustrating subject inclusion from the 2023 and 2024 cohorts of the Intern Health Study (IHS). Numbers in each category indicate participants with at least one feature in that category modeled in the corresponding analysis.

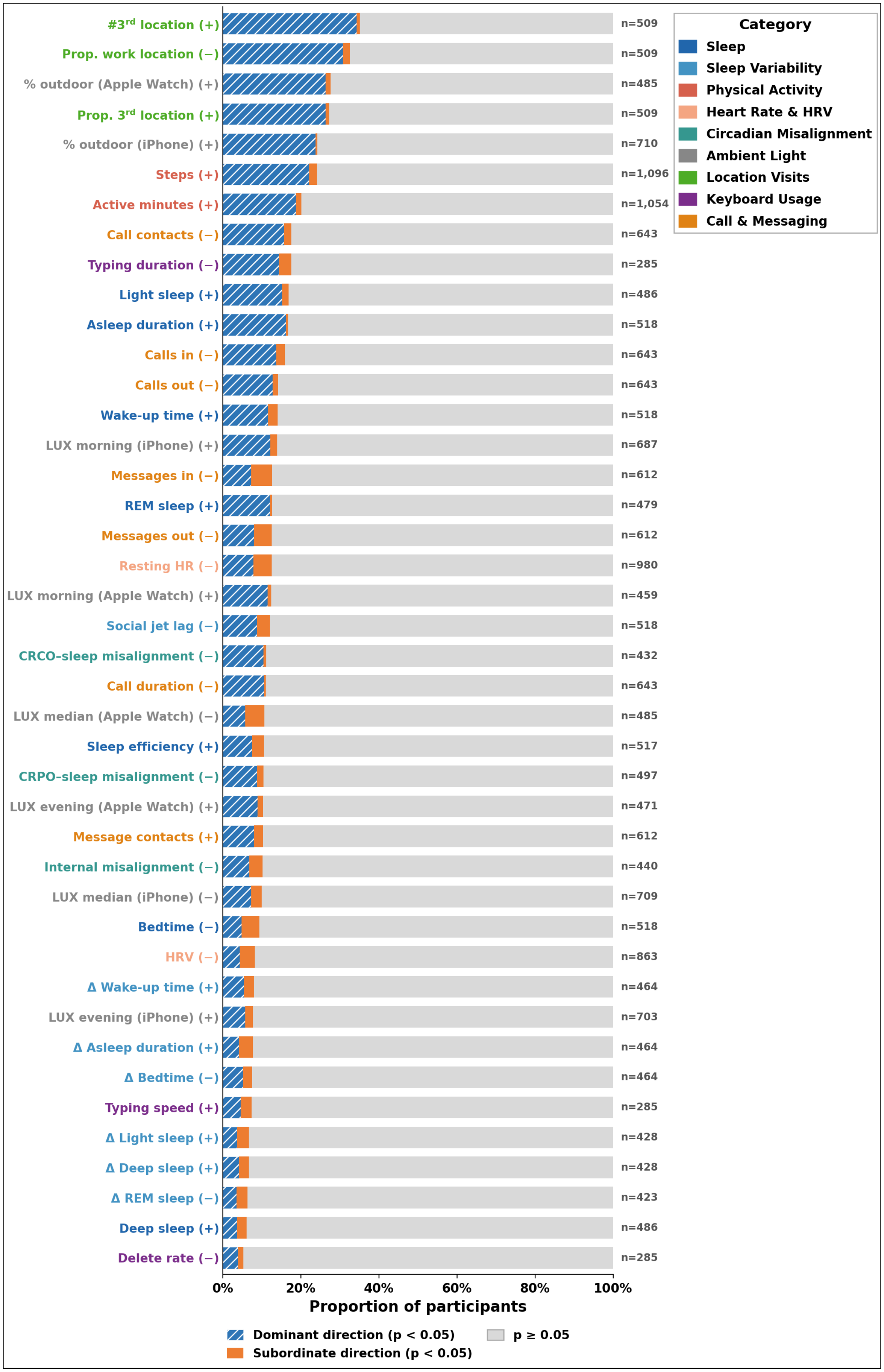

#3rd location (+) n=509
Prop. work location (−) n=509
% outdoor (Apple Watch) (+) n=485
Prop. 3rd location (+) n=509
% outdoor (iPhone) (+) n=710
Steps (+) n=1,096
Active minutes (+) n=1,054
Call contacts (−) n=643
Typing duration (−) n=285
Light sleep (+) n=486
Asleep duration (+) n=518
Calls in (−) n=643
Calls out (−) n=643
Wake-up time (+) n=518
LUX morning (iPhone) (+) n=687
Messages in (−) n=612
REM sleep (+) n=479
Messages out (−) n=612
Resting HR (−) n=980
LUX morning (Apple Watch) (+) n=459
Social jet lag (−) n=518
CRCO–sleep misalignment (−) n=432
Call duration (−) n=643
LUX median (Apple Watch) (−) n=485
Sleep efficiency (+) n=517
CRPO–sleep misalignment (−) n=497
LUX evening (Apple Watch) (+) n=471
Message contacts (+) n=612
Internal misalignment (−) n=440
LUX median (iPhone) (−) n=709
Bedtime (−) n=518
HRV (−) n=863
Δ Wake-up time (+) n=464
LUX evening (iPhone) (+) n=703
Δ Asleep duration (+) n=464
Δ Bedtime (−) n=464
Typing speed (+) n=285
Δ Light sleep (+) n=428
Δ Deep sleep (+) n=428
Δ REM sleep (−) n=423
Deep sleep (+) n=486
Delete rate (−) n=285
0% 20% 40% 60% 80% 100%
Proportion of participants
Dominant direction (p < 0.05)
Subordinate direction (p < 0.05)
p ≥ 0.05
Category
Sleep
Sleep Variability
Physical Activity
Heart Rate & HRV
Circadian Misalignment
Ambient Light
Location Visits
Keyboard Usage
Call & Messaging

**Supplementary Fig. 2 | Distribution of participants by the direction of mood–feature associations for each feature.**

For each feature, the more common direction of associations among participants meeting the $p < 0.05$ threshold was defined as the dominant direction, and the less common direction as the subordinate direction. Associations not meeting this threshold ($p \geq 0.05$) are shown in grey. Features are ordered by the proportion of participants whose associations meet the $p < 0.05$ threshold. The sign after each feature label indicates the dominant direction. n represents the number of participants modeled for each feature.

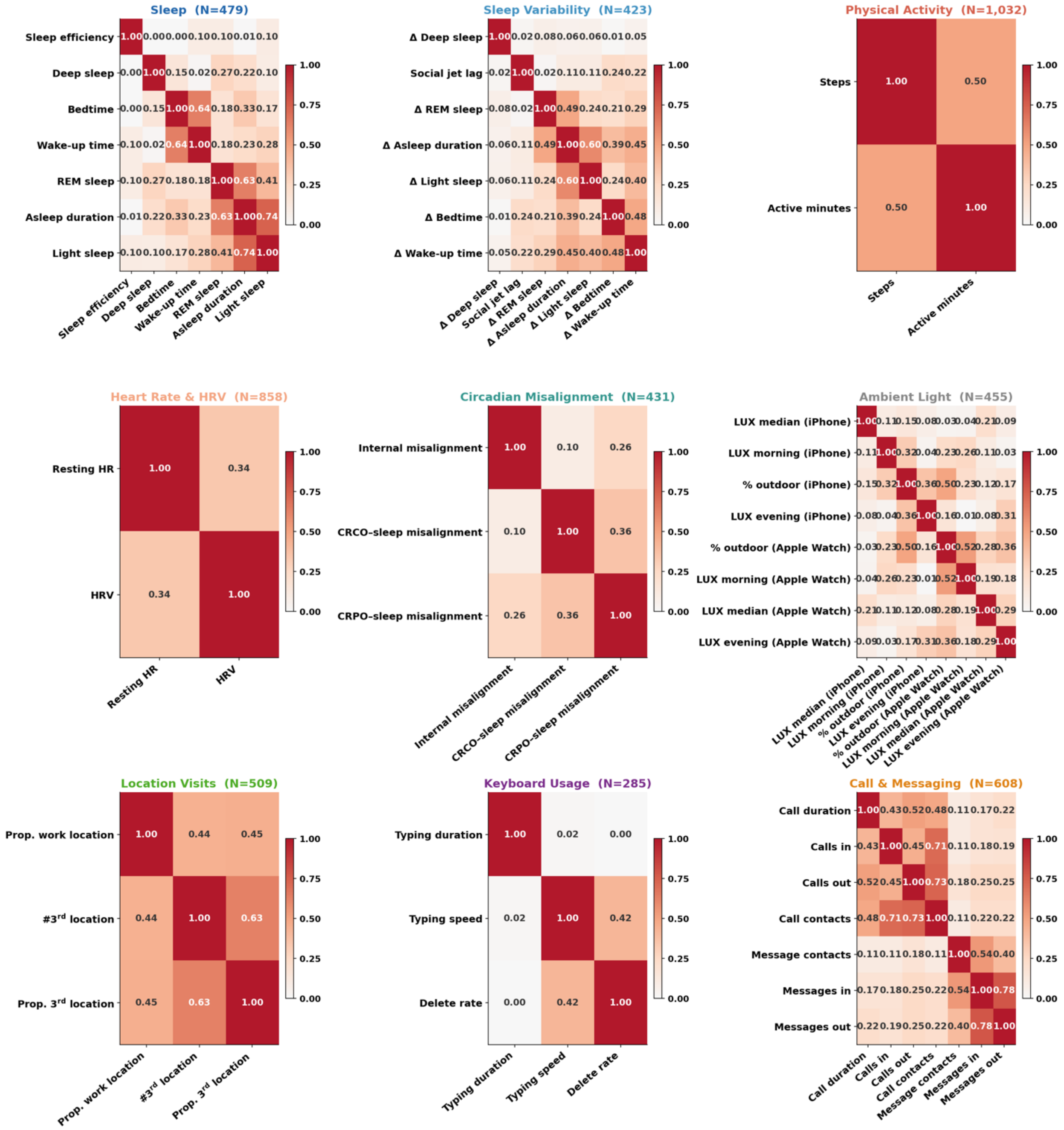


**Supplementary Fig. 3 | Within-category correlations of individual mood–feature coefficients.**
Within-category correlation matrices for nine feature categories. Cell values indicate absolute Spearman correlations between individual regression coefficients. N denotes the number of participants included in each category.

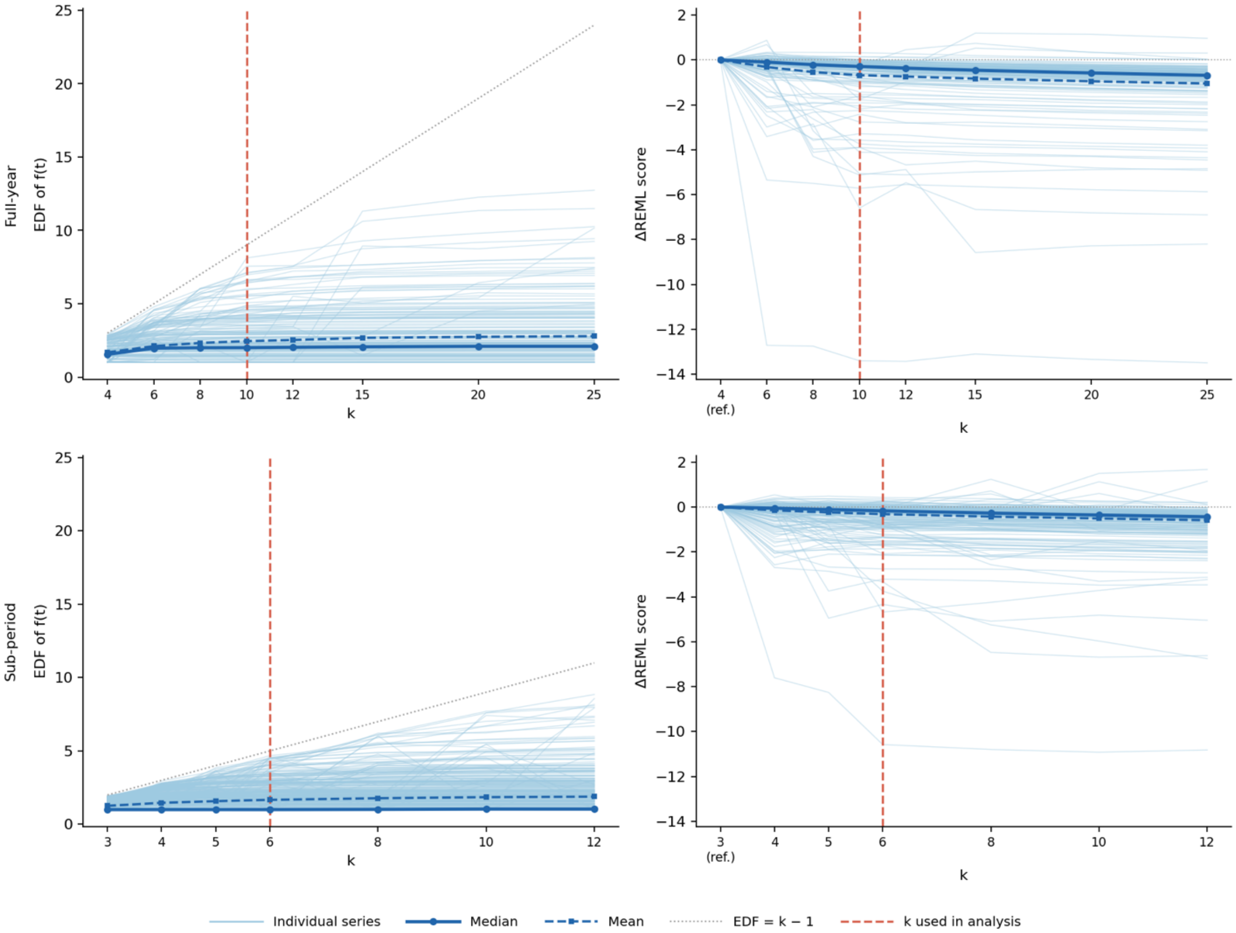


**Supplementary Fig. 4 | Adequacy of the basis dimension (k) of the time smooth**

For 200 randomly selected participants per analysis, the GAM was refitted across a range of k. Left panels show the effective degrees of freedom (EDF) of the time smooth f(t). Right panels show the change in REML score relative to the smallest k tested (ref.). Each individual series is one participant’s model for one randomly selected feature. In the sub-period analysis, each participant contributed up to five series. Median and mean show the median and mean across all individual series at each k tested. Red dashed lines mark the k used in the real analysis (See Methods).

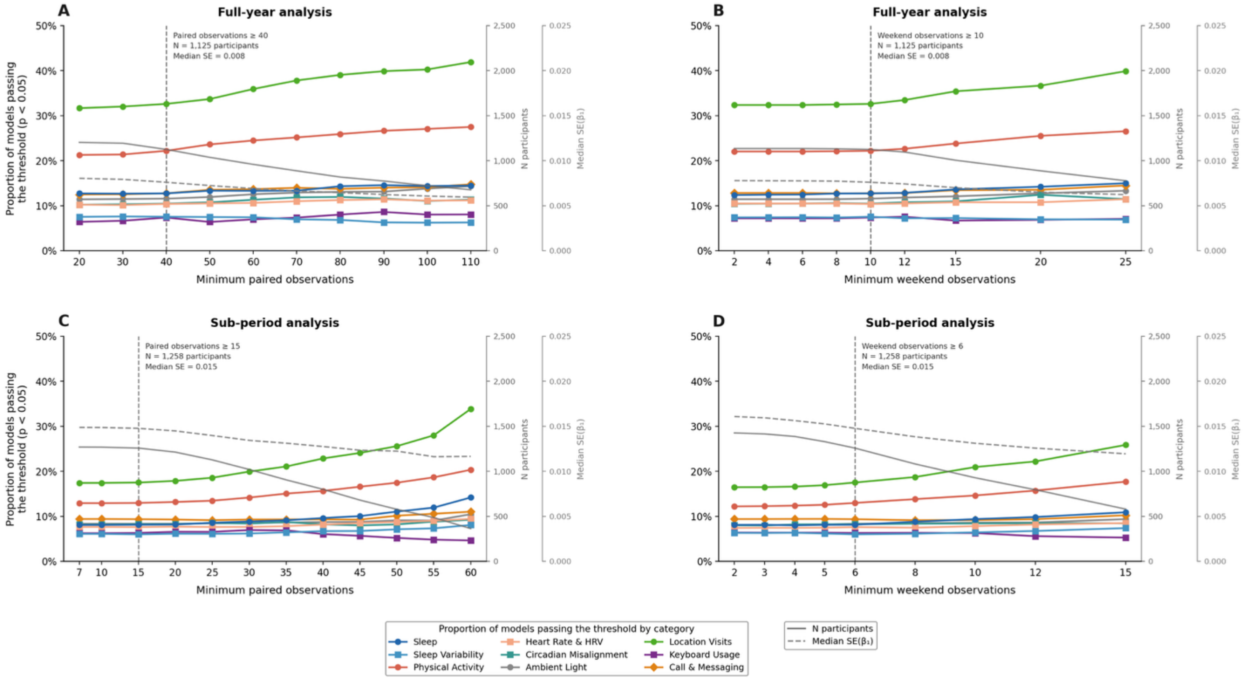


**Supplementary Fig. 5 | Sensitivity of the minimum observation thresholds**
Models were first fitted with lower minimum observation thresholds. Colored lines show the median proportion of models passing the $p < 0.05$ threshold across features in each category. Grey solid and dashed lines show the number of participants retained and the median standard error of the coefficient. Vertical dashed lines mark the thresholds used in the main analyses.
